# Long-Term Outcomes After Adjunctive Yiqi Fumai for Acute Decompensated Ischemic Heart Failure: Extended Follow-Up of ACT-ADIHF

**DOI:** 10.64898/2026.12.28.26371649

**Authors:** Zhao Ge, Xujin Ning, Yijia Du, Maochi Wang, Zihao Lu, Zhiqiang Zhao, Shuai Wang, Xianliang Wang

**Affiliations:** First Teaching Hospital of Tianjin University of Traditional Chinese Medicine, National Clinical Research Center for Chinese Medicine, Tianjin 300381, China; National Clinical Research Center for Chinese Medicine, Tianjin 300381, China

**Keywords:** Key Words: acute heart failure, ischemic heart disease, Yiqi Fumai, mortality; rehospitalization, platelet aggregation inhibitors

## Abstract

**Background:** In ACT-ADIHF, a 7-day course of adjunctive Yiqi Fumai lyophilized injection (YQFM) improved B-type natriuretic peptide response but did not significantly reduce clinical events at 60 days. The baseline DAPT subgroup had a numerically more favorable estimate, but the interaction was not significant. We examined longer-term outcomes and whether treatment effects differed by time and baseline dual antiplatelet therapy (DAPT).

**Methods:** ACT-ADIHF randomized 666 patients hospitalized with acute decompensated ischemic heart failure at 37 Chinese centers to YQFM plus guideline-directed medical therapy or guideline-directed medical therapy alone (332 versus 334 patients). Follow-up ended June 30, 2026. The primary outcome was all-cause death; secondary outcomes were first heart failure rehospitalization and the original trial composite end point. Analyses followed the intention-to-treat principle. Exploratory analyses examined fixed-time risk differences (RDs), time-varying effects, and DAPT subgroups.

**Results:** Over a median 8.68 years, 503 patients died; the hazard ratio (HR) for death was 1.00 (95% CI, 0.86–1.17). The corresponding HRs for first heart failure rehospitalization and the composite end point were 1.01 (95% CI, 0.84–1.22) and 0.99 (95% CI, 0.85–1.15). At 180 days, RDs for death, rehospitalization, and the composite end point were −6.52 (95% CI, −10.82 to −2.23), −6.84 (95% CI, −12.73 to −0.95), and −10.30 (95% CI, −17.31 to −3.30) percentage points, respectively. Treatment-by-time interactions were significant after Holm correction. Among 262 patients receiving DAPT at baseline, RDs for death and the composite end point were −11.03 and −17.92 percentage points, versus −3.58 and −5.33 without DAPT; adjusted interaction tests were not significant.

**Conclusions:** Adjunctive YQFM did not improve long-term clinical outcomes. Lower 180-day risks and numerically more favorable estimates with baseline DAPT were exploratory findings that warrant prospective confirmation.

**Registration:** URL: https://www.chictr.org.cn/; Unique identifier: ChiCTR-IPR-15007396 (parent trial).

**Clinical Perspective:** *What Is New?:*

- In the extended ACT-ADIHF trial, a 7-day course of YQFM did not reduce all-cause death or secondary clinical end points over nearly 9 years of follow-up.
- Exploratory analyses identified lower cumulative risks at 180 days, with differences largely attenuated by 1 year.
- The 180-day estimates for death and the composite end point were numerically more favorable among patients receiving baseline dual antiplatelet therapy, but formal interaction tests did not confirm effect modification.

*What Are the Clinical Implications?:*

- The results do not establish a long-term benefit or justify routine use of YQFM in place of guideline-directed therapy.
- The 180-day findings provide a basis for testing short-course adjunctive therapy in a prospectively designed trial. Baseline antiplatelet treatment may inform trial design, but cannot currently guide selection of patients for YQFM.

## Introduction

Hospitalization for acute decompensated heart failure (ADHF) marks a period of substantial risk. Despite advances in heart failure (HF) treatment, death and recurrent hospitalization are common after discharge.^1–4^ In the European Society of Cardiology HF III Registry, patients discharged after acute HF with reduced ejection fraction had a mortality rate of 19 per 100 person-years; approximately 44% had at least 1 HF readmission within 1 year.^4^ Additional strategies to improve outcomes during and after an acute episode are needed.

Yiqi Fumai lyophilized injection (YQFM), a preparation derived from the traditional formula Shengmai San, contains red ginseng (Panax ginseng), Ophiopogon japonicus, and Schisandra chinensis. Its constituents include ginsenosides, steroidal saponins, and lignans.^5^ The chemical fingerprint of the preparation used in ACT-ADIHF was characterized by high-performance liquid chromatography with ultraviolet detection (Figure S7).^6^

ACT-ADIHF (Assessment of Complementary Treatment with Yiqi Fumai Lyophilized Injection on Acute Decompensated Ischemic Heart Failure) randomized 666 patients to 7 days of YQFM in addition to guideline-directed medical therapy (GDMT) or GDMT alone.^6,7^ In the original trial, cardiac function and quality of life also improved. The proportion with a ≥30% reduction in B-type natriuretic peptide (BNP) at day 8 was higher with YQFM (55.21% versus 41.93%; risk ratio, 1.32 [95% CI, 1.12–1.56]; P<0.001). The 60-day composite clinical end point did not differ significantly (13.88% versus 15.84%; risk ratio, 0.88 [95% CI, 0.60–1.27]; P=0.49). Exploratory subgroup estimates were numerically more favorable with baseline dual antiplatelet therapy (DAPT; hazard ratio [HR], 0.45 [95% CI, 0.22–0.92] versus 1.05 [95% CI, 0.59–1.85] without DAPT), but the interaction was not significant (P=0.069; Figure S1 and Table S1a–S1b).

Whether a 60-day observation period was too short to detect differences in clinical events remained uncertain. Extended follow-up of randomized HF trials can clarify the durability of treatment effects.^8–10^ We therefore examined long-term mortality and morbidity in the original ACT-ADIHF population. We also explored changes in treatment effect over time and potential effect modification by baseline DAPT.

## Methods

### Study Design and Population

This was an extended follow-up of the multicenter, open-label, blinded-end point ACT-ADIHF randomized trial.^6,7^ All patients were eligible for follow-up, regardless of survival at the end of the parent trial, and were analyzed according to their original assignment. No new randomization or study intervention was performed. The ethics committee of the First Teaching Hospital of Tianjin University of Traditional Chinese Medicine approved the study (TYLL2015[K]004); informed consent was obtained in accordance with the approved protocol.

Between October 2015 and October 2018, 37 centers in 20 Chinese provincial-level regions enrolled patients aged 40 to 79 years with coronary artery disease and acute decompensation of chronic HF, left ventricular ejection fraction (LVEF) ≤45%, New York Heart Association (NYHA) class III or IV, and BNP >200 pg/mL. Key exclusions were newly diagnosed acute HF, acute coronary syndrome, hypotension, cardiogenic shock, severe hepatic or renal dysfunction, and planned coronary revascularization or cardiac resynchronization within 2 months. Full eligibility criteria were published previously.^6,7^ Patients were randomized 1:1 using a central interactive web response system, stratified by age, sex, and NYHA class. Both groups received GDMT according to Chinese guidelines in effect during enrollment. The YQFM group received 5.2 g intravenously once daily for 7 consecutive days; controls received GDMT alone.^6,7^

### Data Collection and Outcome Ascertainment

Baseline characteristics, treatments, and events through the original 60-day follow-up were obtained from the parent trial database. Subsequently, designated study personnel contacted patients or relatives every 3 to 6 months, with a common administrative end date of June 30, 2026. Hospitalization and vital status were verified using available clinical records, discharge summaries, death certificates, and legally accessible death registries or regional records. Follow-up forms were standardized; the coordinating center checked data completeness and consistency. Further details are provided in the Supplemental Methods.

The primary end point was death from any cause. Secondary end points were first HF rehospitalization and the original ACT-ADIHF composite of all-cause death, HF hospitalization, acute coronary syndrome, coronary revascularization, malignant arrhythmia, cardiogenic shock, or stroke (time to first event).^6^ HF rehospitalization required an unplanned admission for worsening or new HF as the principal diagnosis, lasting >24 hours (or crossing a calendar day if admission and discharge times were unavailable), and initiation or intensification of HF therapy, including intravenous diuretics, vasoactive drugs, or mechanical circulatory support.^11^ The index admission, planned admissions, and interhospital transfers during the same episode were not counted as new HF rehospitalizations. A blinded clinical end point committee adjudicated suspected events during extended follow-up using prespecified definitions. Previously adjudicated events were retained.

### Statistical Analysis

Continuous variables are summarized as mean (SD) or median (interquartile range [IQR]); categorical variables as number (percentage). Follow-up duration was estimated with the reverse Kaplan–Meier method. All analyses used time from original randomization and retained available follow-up under the intention-to-treat principle. All tests were 2-sided; the significance threshold for the primary analysis was 0.05. Unless specified, P values were nominal and 95% CIs unadjusted for multiplicity.

Kaplan–Meier estimates and log-rank tests were used for all-cause death and the composite end point. The primary treatment estimate was obtained with a Cox proportional hazards model containing treatment assignment alone, with robust standard errors clustered by center. Adjusted models included age, sex, NYHA class, log2 BNP, LVEF, estimated glomerular filtration rate (eGFR), and history of coronary revascularization. Proportional hazards were assessed using Schoenfeld residuals. Restricted mean survival time (RMST) through year 7 was also estimated.

For first HF rehospitalization, death before rehospitalization was a competing event. Cumulative incidence was estimated with the Aalen–Johansen method and compared with the Gray test. Cause-specific Cox models were used for the main relative effect estimate and Fine–Gray models for supplemental analyses. Adjusted models used the same covariates as the primary outcome. Risks and absolute risk differences (RDs;

YQFM minus control, in percentage points) were estimated at 60 and 180 days and annually from years 1 to 10, when both groups had observable risk sets. Centers were resampled 5000 times in a nonparametric cluster bootstrap to calculate standard errors, 95% CIs, and Wald tests for RDs.

We examined the association between baseline DAPT and each outcome using multivariable models adjusted for treatment assignment, age, sex, diabetes, previous myocardial infarction, previous coronary revascularization, NYHA class, log2 BNP, LVEF, and eGFR. Treatment-by-DAPT interaction terms assessed relative effect modification. For absolute effect modification, RDs were compared between subgroups using the same cluster bootstrap. Models were additionally fitted after administrative truncation at 60 days, 180 days, and 1 year.

In exploratory analyses, treatment effects were estimated in 5 intervals (0–60 days, >60–180 days, >180 days–1 year, >1–5 years, and >5 years to study end) using start–stop piecewise Cox or cause-specific Cox models. Joint Wald tests assessed treatment-by-time and treatment-by-DAPT-by-time interactions. Changes in RD between 60 and 180 days and between 180 days and 1 year were estimated using paired cluster bootstrap samples. Holm correction was applied separately to the defined families of interaction tests, as detailed in the Supplemental Methods. Fixed-time comparisons and temporal analyses were exploratory.

Patients without events were censored at the last date the outcome could be reliably assessed or the administrative end date, whichever occurred first. Missing baseline covariates were handled with 50 multiple imputations, with methods compatible with the substantive model and estimates combined using Rubin rules. Sensitivity analyses included complete-case, center-stratified and shared-frailty Cox models, inverse probability of censoring weighting (IPCW), and continuous time-varying treatment effects using restricted cubic splines. Detailed methods and additional missing-outcome scenarios are in the Supplemental Material.

## Results

### Study Population and Follow-Up

All 666 randomized patients (332 assigned YQFM and 334 assigned control) were included in the intention-to-treat cohort (Figure 1). Of these, 665 had postrandomization follow-up; 1 patient assigned YQFM was lost on day 0. Median follow-up was 8.68 years (IQR, 8.32–9.57 years), with 2429.5 person-years for mortality. Vital status at the administrative end date was known for 615 patients (503 deaths and 112 survivors); 51 patients were censored before that date, including the day-0 loss (Table S3).

**Figure 1.**
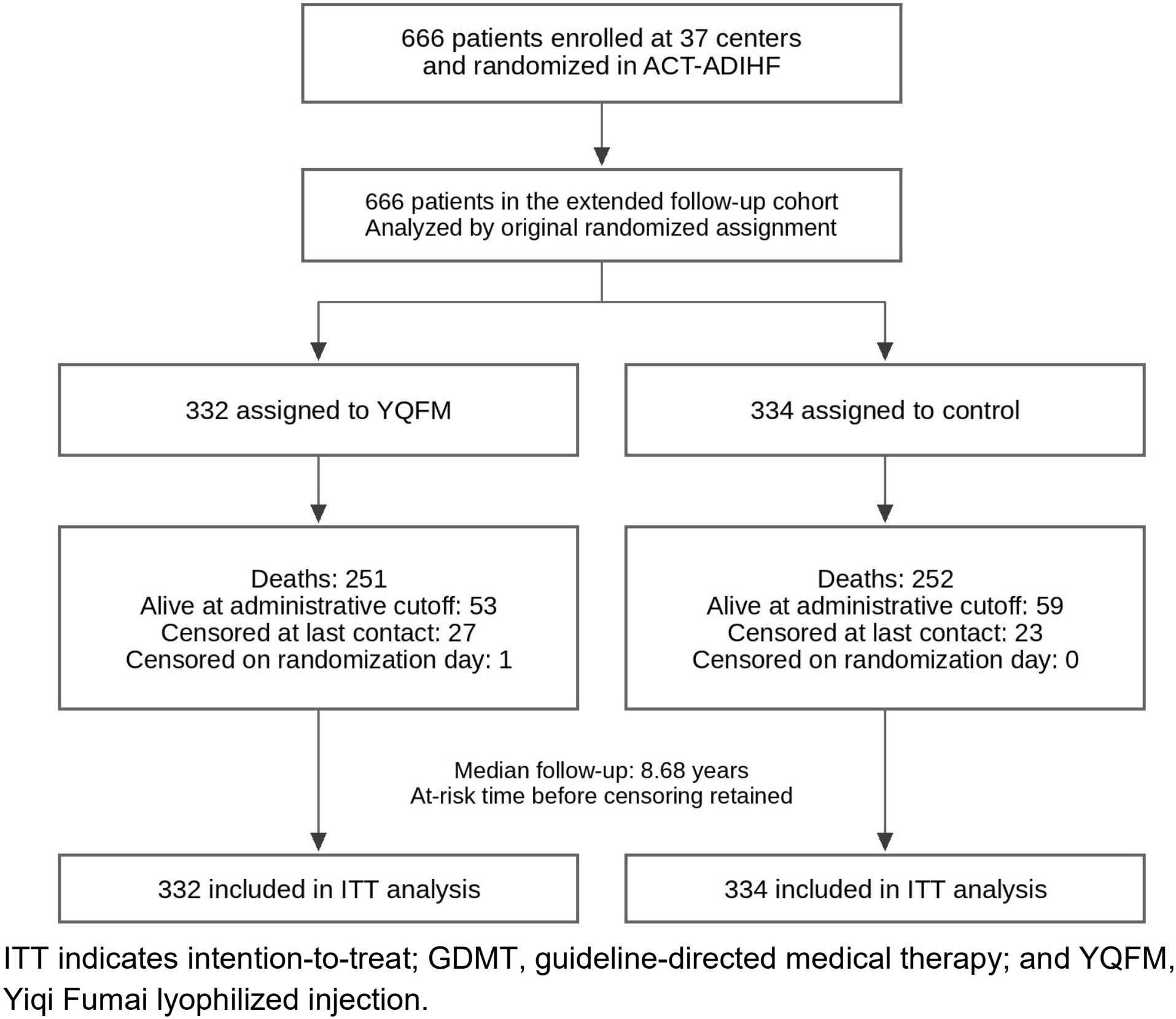
**Study population and extended follow-up.** ITT indicates intention-to-treat; GDMT, guideline-directed medical therapy; and YQFM, Yiqi Fumai lyophilized injection.

### Primary Outcome

During follow-up, 251 patients assigned YQFM and 252 controls died (20.83 versus 20.58 per 100 person-years). Overall survival was similar (log-rank P=0.966; Figure 2A). The unadjusted HR was 1.00 (95% CI, 0.86–1.17; P=0.959), and the adjusted HR was 0.96 (95% CI, 0.82–1.12; P=0.571; Table S14).

**Figure 2.**
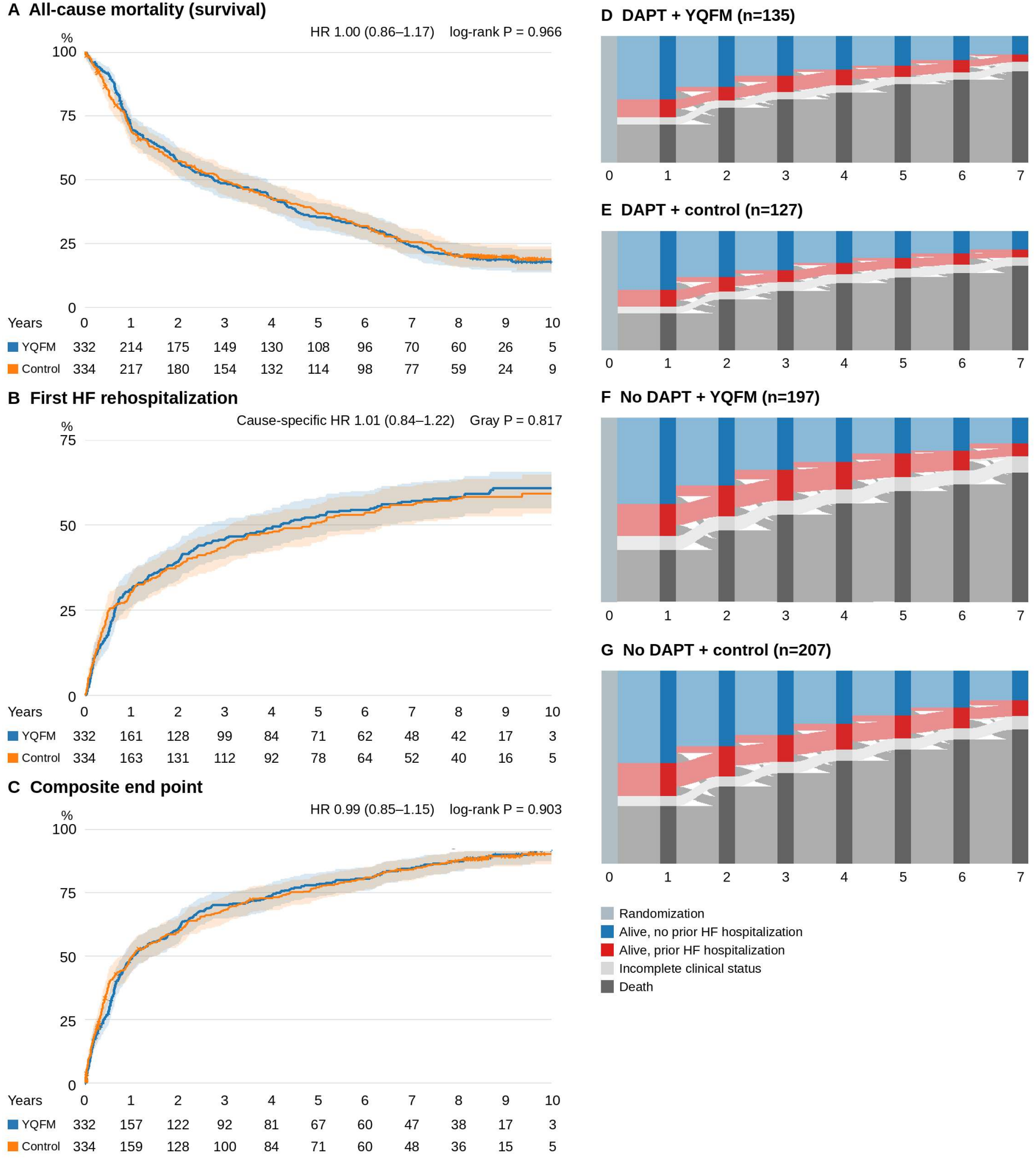
**Long-term clinical outcomes and annual clinical-state transitions.** A All-cause mortality (survival) D DAPT + YQFM (n=135) A, Kaplan–Meier survival; B, cumulative incidence of first HF rehospitalization accounting for competing death; C, cumulative risk of the original composite end point. Shading indicates 95% CIs, and numbers under the curves show patients at risk. D–G, clinical-state transitions by baseline DAPT status and randomized assignment through year 7 (Table S6).

In the exploratory fixed-time analysis, 180-day mortality risk was 8.42% with YQFM and 14.95% with control (RD, −6.52 percentage points [95% CI, −10.82 to −2.23]; P=0.003; Table 2). The RD was −0.30 percentage points at 60 days (95% CI, −3.41 to 2.81; P=0.852) and −1.07 at 1 year (95% CI, −7.38 to 5.24; P=0.740). At 7 years, mortality risks were 76.09% and 74.47%, respectively (RD, 1.62 [95% CI, −4.95 to 8.19] percentage points). At year 10, only 5 and 9 patients remained at risk (Table S4a).

There was no statistical evidence of nonproportionality in the overall Cox model (P=0.286). Seven-year RMST was 3.51 and 3.50 years, respectively (difference, 0.00 years [95% CI, −0.42 to 0.42]).

### Secondary Outcomes

First HF rehospitalization occurred in 187 patients assigned YQFM and 185 controls; 87 and 93 died before rehospitalization. Cumulative incidence did not differ (Gray P=0.817; Figure 2B). The unadjusted cause-specific HR was 1.01 (95% CI, 0.84–1.22; P=0.883), the adjusted HR was 0.99 (95% CI, 0.81–1.20; P=0.890), and the subdistribution HR was 1.02 (95% CI, 0.84–1.25; Table S14).

The composite end point occurred in 281 and 282 patients, respectively (HR, 0.99 [95% CI, 0.85–1.15]; P=0.893; adjusted HR, 0.96 [95% CI, 0.82–1.12]; Table S14 and Figure 2C). At 180 days, first HF rehospitalization risk was 17.45% versus 24.29% (RD, −6.84 [95% CI, −12.73 to −0.95] percentage points; P=0.023); composite risk was 27.02% versus 37.32% (RD, −10.30 [95% CI, −17.31 to −3.30] percentage points; P=0.004). Differences were smaller at 60 days and 1 year. No significant differences were observed at annual time points from year 1 onward (Table 2; Tables S4b–S4c and S8).

### Baseline DAPT and Treatment Effect

Baseline DAPT status was available for everyone: 262 (39.3%) received DAPT (135 YQFM, 127 control), and 404 did not (197 YQFM, 207 control). Previous coronary revascularization was more frequent with DAPT (59.9% versus 42.6%; Table S2 and Figure 3). DAPT was not significantly associated with long-term death, first HF rehospitalization, or composite events after adjustment (HRs, 1.07 [95% CI, 0.90–1.26], 0.89 [95% CI, 0.75–1.07], and 1.02 [95% CI, 0.88–1.18], respectively; Table 1 and Figure S2).

**Figure 3.**
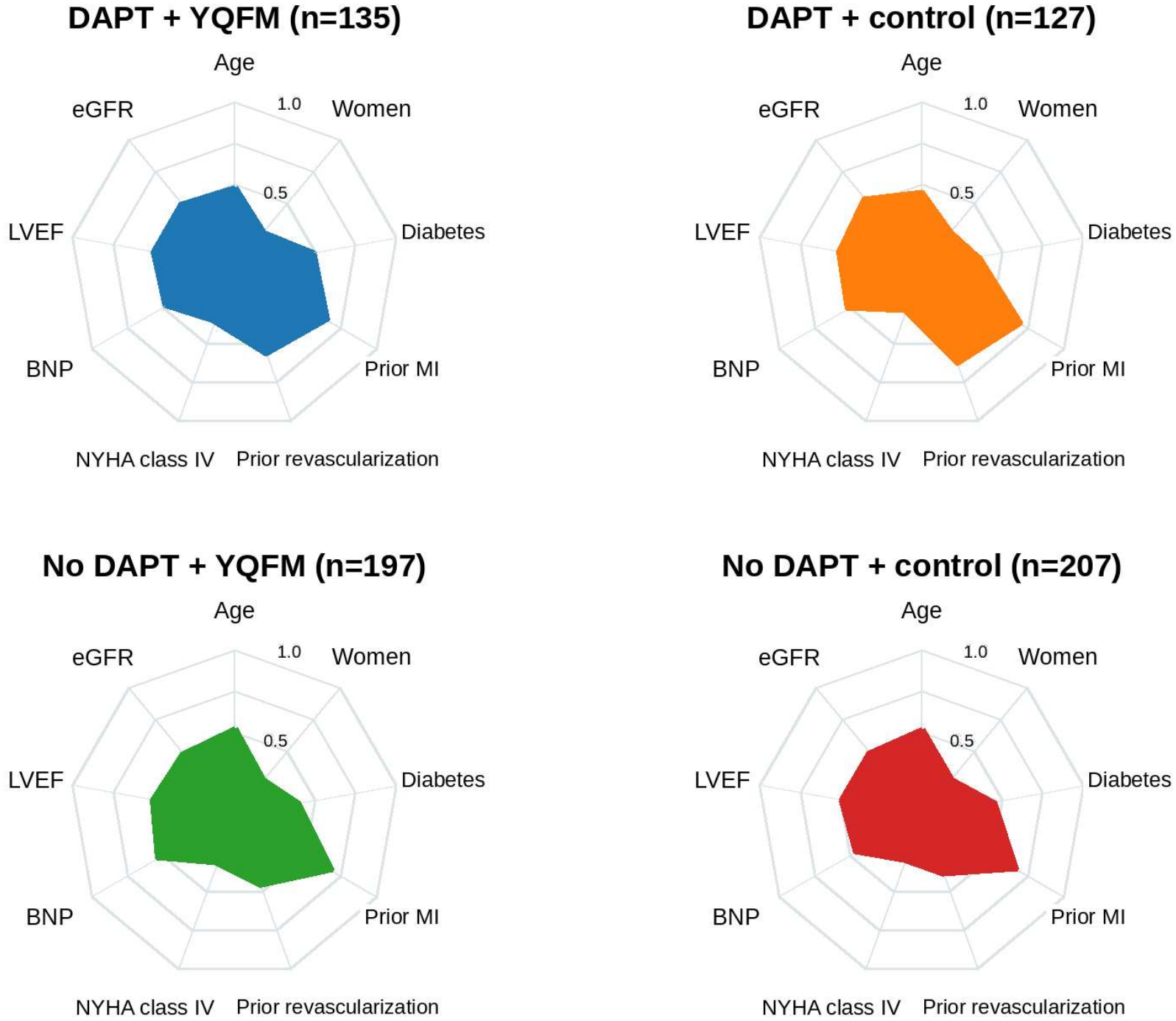
Baseline characteristics by DAPT status and randomized treatment. Radar plots summarize the 4 patient strata. Categorical axes show proportions among patients with available data; continuous axes show normal cumulative probabilities of standardized group means. Unscaled values are provided in Table S2. MI indicates myocardial infarction.

**Table 1.** **Association of Baseline DAPT With Long-Term Clinical Outcomes**

| **Outcome** | **DAPT<br>Events / N; rate** | **No DAPT<br>Events / N; rate** | **Adjusted HR (95% CI)** | **P value** |
|---|---|---|---|---|
| All-cause death | 200/262<br>21.29 | 303/404<br>20.33 | 1.07 (0.90–1.26) | 0.458 |
| First HF rehospitalization | 139/262<br>19.83 | 233/404<br>22.48 | 0.89 (0.75–1.07) | 0.211 |
| Original composite end point | 219/262<br>34.12 | 344/404<br>34.13 | 1.02 (0.88–1.18) | 0.780 |

Rates are events per 100 person-years. DAPT indicates dual antiplatelet therapy; HF, heart failure; and HR, hazard ratio. HRs are adjusted for the covariates listed in Methods.

**Table 2.** **Cumulative Clinical Events and Estimated Risks by Treatment and Baseline DAPT**

| **Follow-up<br>time** | **Overall population** |  | **Baseline DAPT** |  | **No baseline DAPT** |  |
| **Follow-up<br>time** | **YQFM<br>(N=332)** | **Control<br>(N=334)** | **YQFM<br>(N=135)** | **Control<br>(N=127)** | **YQFM<br>(N=197)** | **Control<br>(N=207)** |
|---|---|---|---|---|---|---|
| **A. All-cause death** |  |  |  |  |  |  |
| 60 days | 13 (4.02%) | 14 (4.32%) | 4 (3.03%) | 7 (5.67%) | 9 (4.71%) | 7 (3.50%) |
| 180 days | 27 (8.42%) | 48 (14.95%) | 8 (6.08%) | 21 (17.11%) | 19 (10.05%) | 27 (13.63%) |
| 1 year | 95 (30.30%) | 100 (31.37%) | 40 (31.15%) | 39 (31.97%) | 55 (29.71%) | 61 (31.01%) |
| 2 years | 134 (43.00%) | 136 (42.80%) | 58 (45.40%) | 54 (44.53%) | 76 (41.33%) | 82 (41.74%) |
| 3 years | 160 (51.47%) | 160 (50.48%) | 67 (52.52%) | 63 (52.17%) | 93 (50.74%) | 97 (49.44%) |
| 4 years | 179 (57.66%) | 181 (57.25%) | 74 (58.06%) | 71 (59.06%) | 105 (57.38%) | 110 (56.15%) |
| 5 years | 201 (64.82%) | 199 (63.08%) | 83 (65.18%) | 77 (64.28%) | 118 (64.58%) | 122 (62.34%) |
| 6 years | 213 (68.73%) | 215 (68.26%) | 88 (69.14%) | 82 (68.64%) | 125 (68.45%) | 133 (68.02%) |
| 7 years | 235 (76.09%) | 234 (74.47%) | 97 (76.49%) | 90 (75.61%) | 138 (75.81%) | 144 (73.78%) |
| 8 years | 246 (79.85%) | 250 (79.79%) | 101 (79.85%) | 95 (79.96%) | 145 (79.84%) | 155 (79.67%) |
| 9 years | 250 (81.44%) | 251 (80.25%) | 103 (81.90%) | 95 (79.96%) | 147 (81.08%) | 156 (80.39%) |
| 10 years | 251 (82.21%) | 252 (81.24%) | 104 (83.91%) | 96 (82.19%) | 147 (81.08%) | 156 (80.39%) |
| **B. First HF rehospitalization** |  |  |  |  |  |  |
| 60 days | 27 (8.36%) | 29 (8.98%) | 8 (6.06%) | 10 (8.13%) | 19 (9.95%) | 19 (9.50%) |
| 180 days | 56 (17.45%) | 78 (24.29%) | 20 (15.24%) | 28 (22.87%) | 36 (18.97%) | 50 (25.16%) |
| 1 year | 98 (30.89%) | 97 (30.29%) | 41 (31.59%) | 31 (25.36%) | 57 (30.38%) | 66 (33.32%) |
| 2 years | 123 (39.06%) | 121 (37.92%) | 51 (39.59%) | 41 (33.81%) | 72 (38.66%) | 80 (40.46%) |
| 3 years | 143 (45.59%) | 138 (43.33%) | 59 (45.99%) | 47 (38.89%) | 84 (45.29%) | 91 (46.07%) |
| 4 years | 153 (48.85%) | 152 (47.80%) | 63 (49.19%) | 52 (43.13%) | 90 (48.60%) | 100 (50.66%) |
| 5 years | 164 (52.45%) | 161 (50.70%) | 67 (52.39%) | 55 (45.74%) | 97 (52.47%) | 106 (53.72%) |
| 6 years | 170 (54.40%) | 169 (53.27%) | 71 (55.59%) | 58 (48.35%) | 99 (53.57%) | 111 (56.27%) |
| 7 years | 177 (56.71%) | 177 (55.85%) | 73 (57.23%) | 61 (50.96%) | 104 (56.33%) | 116 (58.82%) |
| 8 years | 181 (58.04%) | 182 (57.49%) | 75 (58.90%) | 62 (51.83%) | 106 (57.44%) | 120 (60.95%) |
| 9 years | 187 (60.77%) | 184 (58.18%) | 77 (61.92%) | 62 (51.83%) | 110 (60.03%) | 122 (62.04%) |
| 10 years | 187 (60.77%) | 185 (59.24%) | 77 (61.92%) | 62 (51.83%) | 110 (60.03%) | 123 (63.65%) |
| **C. Composite end point** |  |  |  |  |  |  |
| **Follow-up<br>time** | **YQFM<br>(N=332)** | **Control<br>(N=334)** | **YQFM<br>(N=135)** | **Control<br>(N=127)** | **YQFM<br>(N=197)** | **Control<br>(N=207)** |
| 60 days | 46 (14.19%) | 50 (15.44%) | 15 (11.35%) | 24 (19.44%) | 31 (16.14%) | 26 (12.99%) |
| 180 days | 87 (27.02%) | 120 (37.32%) | 30 (22.83%) | 50 (40.75%) | 57 (29.90%) | 70 (35.22%) |
| 1 year | 155 (48.79%) | 159 (49.64%) | 61 (47.06%) | 60 (49.04%) | 94 (49.95%) | 99 (50.01%) |
| 2 years | 190 (60.21%) | 189 (59.19%) | 77 (59.89%) | 73 (60.04%) | 113 (60.40%) | 116 (58.69%) |
| 3 years | 220 (69.99%) | 217 (68.11%) | 88 (68.72%) | 82 (67.69%) | 132 (70.85%) | 135 (68.38%) |
| 4 years | 231 (73.58%) | 232 (72.90%) | 94 (73.53%) | 90 (74.55%) | 137 (73.60%) | 142 (71.95%) |
| 5 years | 245 (78.15%) | 245 (77.10%) | 99 (77.54%) | 94 (78.06%) | 146 (78.55%) | 151 (76.54%) |
| 6 years | 252 (80.43%) | 256 (80.65%) | 103 (80.75%) | 98 (81.57%) | 149 (80.20%) | 158 (80.11%) |
| 7 years | 264 (84.39%) | 267 (84.20%) | 107 (84.03%) | 101 (84.20%) | 157 (84.60%) | 166 (84.20%) |
| 8 years | 273 (87.38%) | 277 (87.50%) | 111 (87.40%) | 105 (87.71%) | 162 (87.35%) | 172 (87.39%) |
| 9 years | 279 (89.94%) | 281 (89.30%) | 113 (89.97%) | 106 (89.08%) | 166 (89.92%) | 175 (89.20%) |
| 10 years | 281 (91.74%) | 282 (90.27%) | 113 (89.97%) | 106 (89.08%) | 168 (92.44%) | 176 (90.75%) |

Numbers are observed cumulative events; percentages are estimated risks, not crude proportions. Kaplan–Meier estimates were used for death and composite events; Aalen–Johansen estimates were used for first HF rehospitalization. DAPT indicates dual antiplatelet therapy; HF, heart failure; and YQFM, Yiqi Fumai lyophilized injection. NE indicates no patients remaining at risk; late estimates are based on small risk sets. Risk sets, CIs, RDs, and interaction tests are in Tables S4, S5, and S8.

During full follow-up, mortality HRs for YQFM were 0.98 (95% CI, 0.70–1.36) with DAPT and 0.95 (95% CI, 0.74–1.22) without DAPT. Corresponding HRs for HF rehospitalization were 1.12 and 0.92 and for the composite end point 0.94 and 0.98; all Holm-adjusted interaction P values were 1.000 (Figure 4 and Table S5a).

**Figure 4.**
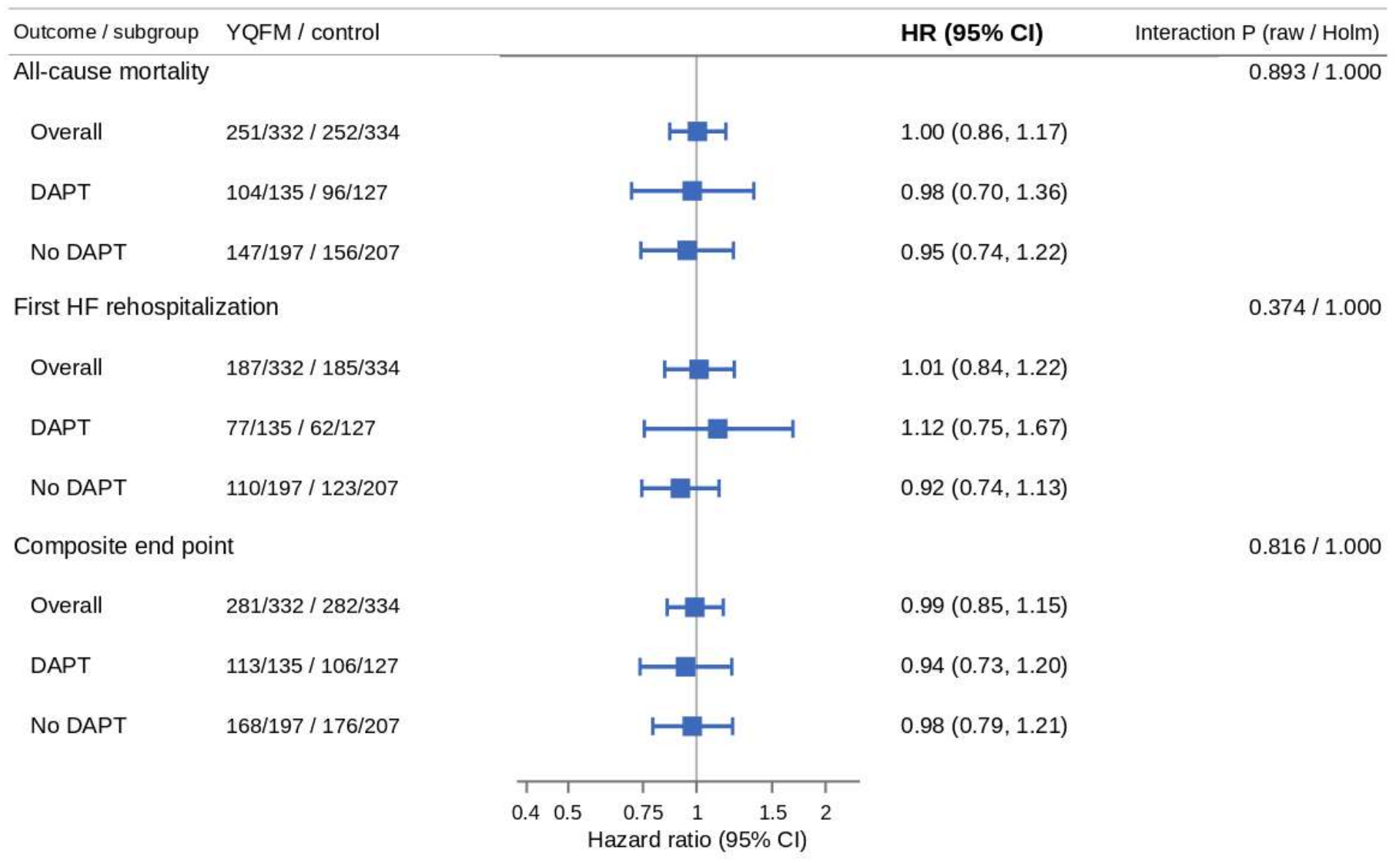
**Long-term treatment effects by baseline dual antiplatelet therapy.** The overall HRs are unadjusted; subgroup HRs are adjusted estimates from the treatment-by-DAPT interaction model. HF rehospitalization HRs are cause-specific. Raw and Holm-adjusted interaction P values are shown.

At 60 days, the RD for composite events in patients receiving DAPT was −8.08 percentage points (95% CI, −16.53 to 0.36; P=0.061). At 180 days, mortality RDs were −11.03 (95% CI, −18.39 to −3.68) and −3.58 (95% CI, −8.61 to 1.46) with and without DAPT, respectively. Composite RDs were −17.92 (95% CI, −29.40 to −6.45) and −5.33 (95% CI, −14.09 to 3.43); HF rehospitalization RDs were −7.63 (95% CI, −18.48 to 3.21) and −6.19 (95% CI, −12.55 to 0.17). The corresponding differences in RD were −7.45, −12.59, and −1.44 percentage points; adjusted interaction P values were 0.759, 0.759, and 1.000, respectively (Figures 5–6 and Tables S5 and S8). In models truncated at 180 days, HRs for death were 0.32 and 0.72, and for composite events 0.50 and 0.87, in the DAPT and non-DAPT subgroups, respectively. No relative-scale interactions remained significant after correction (Table S9). Differences had largely attenuated by 1 year. Long-term subgroup curves are shown in Figure S4; annual clinical-state transitions are shown in Figure 2D–2G and Table S6.

**Figure 5.**
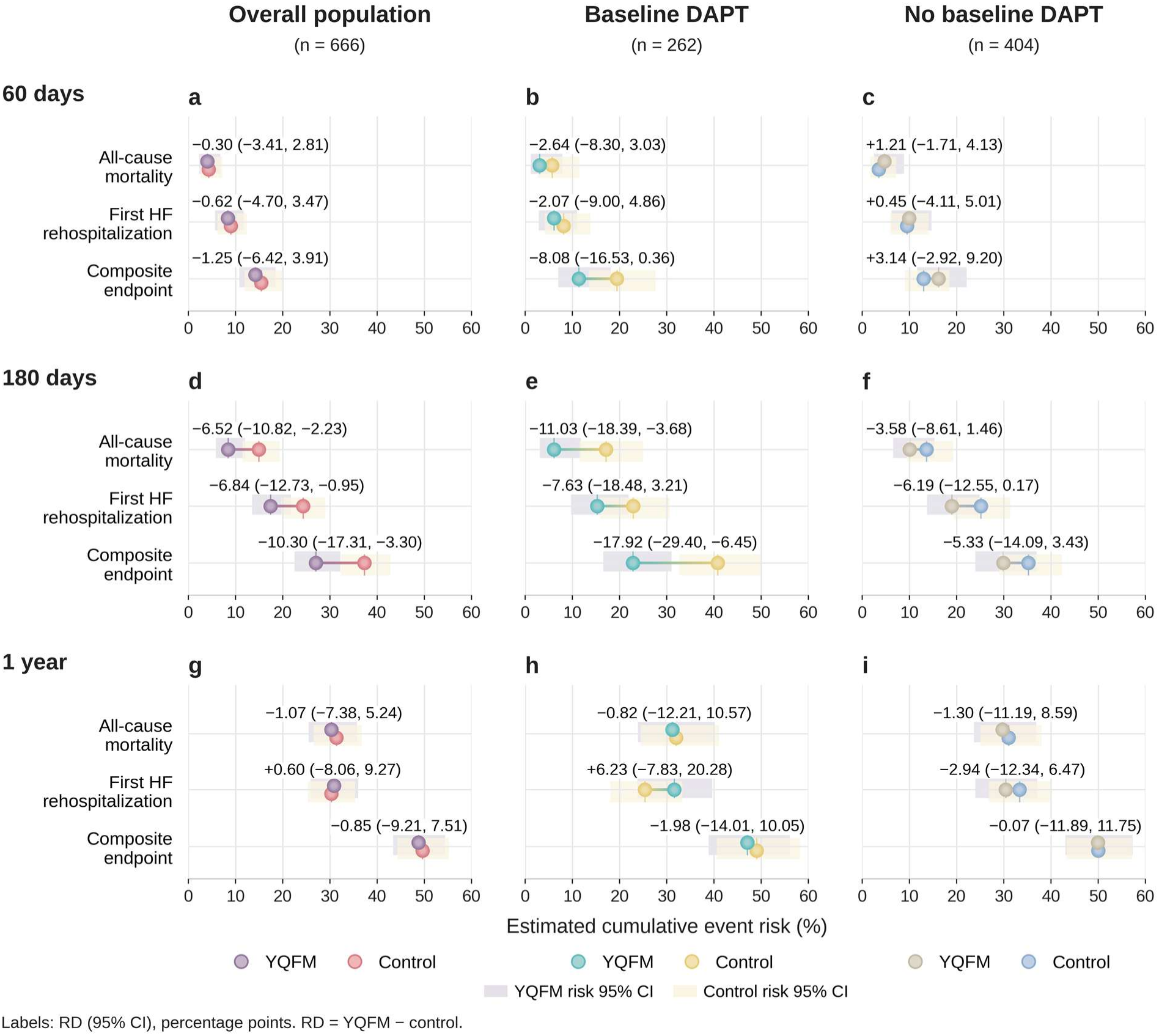
**Estimated risks at 60 days, 180 days, and 1 year. Rows show time points and columns show the overall cohort, baseline DAPT, and no baseline DAPT**. Each dumbbell connects the randomized groups; shaded bars are pointwise 95% CIs for estimated risks. Labels show RD (95% CI) in percentage points. RD = YQFM minus control. These comparisons are exploratory.

**Figure 6.**
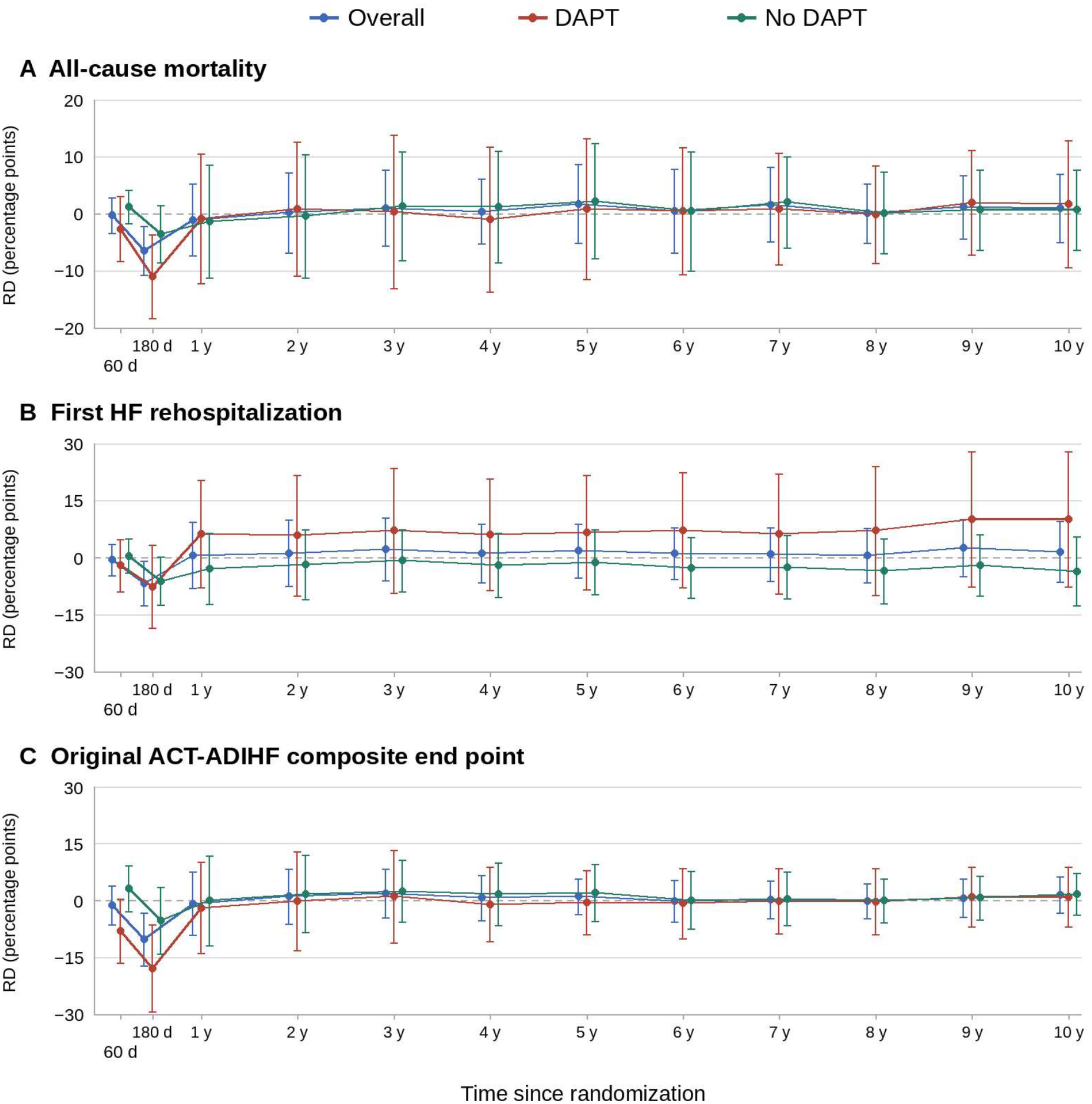
**Absolute risk differences during follow-up.** RDs and pointwise 95% CIs are shown for the overall cohort and DAPT subgroups at fixed time points. Estimates near the end of follow-up should be interpreted with caution. RD = YQFM minus control.

### Temporal Patterns

From day 60 to day 180, the HRs for death, first HF rehospitalization, and the composite end point were 0.40 (95% CI, 0.22–0.73), 0.56 (95% CI, 0.38–0.82), and 0.56 (95% CI, 0.39–0.80), respectively. From day 180 to year 1, these HRs were 1.27 (95% CI, 0.88– 1.83), 2.09 (95% CI, 1.12–3.90), and 1.66 (95% CI, 1.08–2.53). Treatment-by-time interactions remained significant after Holm correction (P=0.039, 0.003, and 0.007). Estimates after year 1 were near unity (Figure S3 and Table S10). Three-way interactions with DAPT and time did not remain significant after correction (P=0.268, 0.178, and 0.119).

From day 60 to day 180, RDs decreased by 6.23, 6.22, and 9.05 percentage points for the 3 outcomes, respectively; from day 180 to year 1, they increased by 5.45, 7.44, and 9.45 percentage points. In patients receiving DAPT, mortality and composite RDs decreased by 8.40 and 9.84 percentage points between days 60 and 180 (Table S11). These changes are consistent with attenuation of the cumulative between-group differences after 180 days.

### Sensitivity Analyses

Mortality estimates were similar in complete-case, center-stratified, frailty, and IPCW models and alternative assumptions for participants lost to follow-up (Figure S5 and Table S7). IPCW analyses yielded overall 180-day RDs of −6.78, −6.50, and −10.10 percentage points for death, first HF rehospitalization, and the composite end point, respectively (all nominal P<0.05). Among patients with baseline DAPT, corresponding weighted RDs were −10.77, −7.82, and −17.76 (Table S12). Complete-case subgroup and prognostic estimates were consistent with imputed estimates (Table S13). Time-varying spline models supported an early difference followed by attenuation, with wide CIs later in follow-up (Figure S6).

## Discussion

In this extended follow-up of ACT-ADIHF, a 7-day course of YQFM added to GDMT did not reduce all-cause mortality over a median of 8.68 years. The same was true for first HF rehospitalization and the original composite clinical end point. Exploratory analyses showed lower cumulative risks at 180 days, with attenuation by 1 year. Although mortality and composite end point estimates at 180 days were numerically more favorable among patients receiving DAPT at baseline, formal interaction tests did not support effect modification.

### Early and Late Outcomes

After an admission for ADHF, residual congestion, myocardial injury, neurohormonal activation, renal dysfunction, and incomplete implementation of GDMT contribute to substantial early risk.^2^ Recent trials have demonstrated the importance of intervention during this period. In STRONG-HF, rapid optimization of GDMT and close follow-up reduced 180-day death or HF readmission (15.2% versus 23.3%).^12^ EMPULSE demonstrated clinical benefit at 90 days with initiation of empagliflozin during an acute HF admission.^13^ A risk-based care and rapid follow-up strategy also improved early outcomes in COACH.^14^ These studies support efforts to improve care during the vulnerable period, although their interventions and populations differ from those of ACT-ADIHF.

The parent trial showed improved BNP response but no significant difference in the 60-day composite end point.^6^ In the present analysis, the largest cumulative between-group differences were observed at 180 days, and the relative treatment estimates varied over time. IPCW analyses gave similar 180-day results. These findings raise the possibility that a short course of YQFM affects early outcomes. They do not, however, establish a 180-day treatment benefit, given the exploratory comparisons and absence of a long-term effect.

The smaller cumulative differences at 1 year are consistent with higher HRs for rehospitalization and composite events from day 180 to year 1. Interval-specific hazards are conditional on remaining at risk. Differences in earlier events may change the composition of subsequent risk sets; higher later HRs cannot be taken as evidence of withdrawal rebound or delayed harm. Nor can these analyses determine whether treatment postponed events in individual patients.

The high mortality in both groups was notable. Registry studies have documented substantial long-term mortality after HF hospitalization, particularly in HF with reduced ejection fraction.^15,16^ Ischemic etiology and advanced functional impairment may account in part for the high risk in ACT-ADIHF. Cross-study comparisons are limited by differences in eligibility and treatment era. Myocardial scar burden was associated with adverse outcomes in REVIVED-BCIS2.^17^ Changes in natriuretic peptides explain only a limited proportion of treatment effects on mortality across HF trials, and successful early decongestion with acetazolamide in ADVOR did not demonstrate a corresponding reduction in 3-month death or HF rehospitalization.^18,19^ Improvement in acute physiology thus need not translate into durable benefit. A 7-day course of YQFM may have limited influence on progressive ischemic myocardial damage and remodeling; subsequent changes in HF and coronary therapies could also affect outcomes.

### Findings in Patients Receiving DAPT

The 180-day mortality and composite estimates in the DAPT subgroup were directionally consistent with the exploratory findings from the parent trial. This observation should not be interpreted as evidence that DAPT enhances the effect of YQFM. Baseline DAPT was not randomly assigned; it may identify patients with different coronary disease characteristics and indications for antithrombotic therapy. Prior revascularization was substantially more common in patients receiving DAPT. There is a biological rationale for investigating this question. Aspirin and P2Y12 inhibitors inhibit platelet activation through cyclooxygenase-1 and P2Y12 signaling, respectively.^20^ Platelets also contribute to vascular inflammation and endothelial dysfunction, and platelet–leukocyte interactions may persist despite conventional antiplatelet therapy.^21,22^ YQFM contains ginsenosides and other compounds.^5,23^ In experimental studies, ginsenoside Re inhibited high-shear platelet activation through the von Willebrand factor–GPIb and PI3K/Akt pathway; ginsenoside Rb1 inhibited shear-induced platelet activation through Piezo1.^24,25^ Other studies suggest that YQFM or its constituents may attenuate myocardial fibrosis, endothelial-to-mesenchymal transition, mitochondrial dysfunction, and cell death.^23,26–28^ Complementary effects on these processes are possible, but have not been demonstrated in patients receiving both therapies.

In preclinical experiments, YQFM did not substantially alter selected cytochrome P450 activities or the pharmacokinetics of aspirin and clopidogrel.^29^ This does not establish clinical safety, especially with respect to bleeding. Longitudinal antiplatelet use, platelet function, bleeding events, and molecular markers were not systematically assessed.

Moreover, neither absolute- nor relative-scale interaction tests supported a differential treatment effect after correction. Credible subgroup inferences require formal testing, a coherent rationale, and independent confirmation.^30^ These data therefore identify a question for future trials, rather than a subgroup in which YQFM can be recommended.

### Strengths and Limitations

Strengths include the multicenter randomized cohort, inclusion of all randomized patients rather than only those surviving to extended follow-up, prolonged observation, blinded event adjudication, and complementary absolute and relative estimates accounting for competing death when relevant.

Several limitations warrant attention. The parent trial was powered for BNP response, not long-term clinical events, fixed-time differences, or interactions. The 180-day and temporal analyses were exploratory; multiple comparisons and sparse events create a risk of chance findings despite correction of the interaction tests. DAPT was measured only at baseline, and confounding by indication limits prognostic comparisons. We lacked complete longitudinal drug exposure and adherence information. Some participants were lost to follow-up, and IPCW cannot eliminate bias from unmeasured predictors of censoring. Few remained at risk at year 10. Finally, the trial enrolled patients with ischemic HF and LVEF ≤45% between 2015 and 2018; changes in contemporary GDMT and the restricted study population limit generalizability.

## Conclusions

A 7-day course of adjunctive YQFM did not improve long-term clinical outcomes in ACT-ADIHF. Lower 180-day risks of death, first HF rehospitalization, and composite events, and numerically more favorable estimates for death and composite events with baseline DAPT, were exploratory. The interaction tests did not confirm effect modification. A prospective trial focused on the early postdecompensation period is needed before clinical use can be recommended on the basis of these findings.

## Data Availability

Data Availability Individual participant data will not be made publicly available because of participant privacy, informed consent terms, and regulatory restrictions. Summary-level results supporting the findings of this study are presented in the article and Supplemental Material; additional aggregate results and analytic methods are available from the corresponding author upon reasonable request.

## Acknowledgments

We extend our deepest gratitude to the investigators and institutions who will collaborate in this study and all participants who will cooperate with our research. Author Contributions X. Wang, Z. Ge, X. Ning, and Y. Du conceived and designed this extended follow-up study. Z. Ge, X. Ning, Y. Du, M. Wang, Z. Lu, Z. Zhao, and S. Wang acquired, verified, and curated the long-term follow-up data. Z. Ge, X. Ning, and Y. Du performed the statistical analysis and visualization and drafted the manuscript. Z. Zhao, S. Wang, and X. Wang provided methodological input and study supervision, and X. Wang obtained funding. All authors critically revised the manuscript for important intellectual content, approved the final version for submission, and agreed to be accountable for all aspects of the work.

## References

1. Gottlieb M, Bellolio F, Long B, Storrow A. Advances in the management of acute decompensated heart failure. BMJ. 2025;391:e084242. doi: 10.1136/bmj-2025-084242

2. Metra M, Tomasoni D, Adamo M, Bayes-Genis A, Filippatos G, Abdelhamid M, Adamopoulos S, Anker SD, Antohi L, Böhm M, Braunschweig F, Ben Gal T, Butler J, Cleland JGF, Cohen-Solal A, Damman K, Gustafsson F, Hill L, Jankowska EA, Lainscak M, Lund LH, McDonagh T, Mebazaa A, Moura B, Mullens W, Piepoli M, Ponikowski P, Rakisheva A, Ristic A, Savarese G, Seferovic P, Sharma R, Tocchetti CG, Yilmaz MB, Vitale C, Volterrani M, von Haehling S, Chioncel O, Coats AJS, Rosano G. Worsening of chronic heart failure: definition, epidemiology, management and prevention. A clinical consensus statement by the Heart Failure Association of the European Society of Cardiology. Eur J Heart Fail. 2023;25:776–791. doi: 10.1002/ejhf.2874

3. GBD 2023 Heart Failure Collaborators. Global, regional, and national burden of heart failure, 1990–2023: a systematic analysis for the Global Burden of Disease Study 2023. JAMA Cardiol. 2026;11:1053–1079. doi: 10.1001/jamacardio.2026.4068

4. Lund LH, Maggioni AP, Crespo-Leiro MG, Laroche C, Gotsman I, Pojskic B, Vataman EB, Grigorica L, Sisakian H, Glavas D, Brito DA, Anker S, Chioncel O, Filippatos G, Lainscak M, McDonagh TA, Mebazaa A, Piepoli M, Ruschitzka F, Savarese G, Seferović PM, Metra M, Rosano G, ESC EORP HF III National Leaders and Investigators. Outcomes of heart failure with reduced, mildly reduced, or preserved ejection fraction: the ESC HF III registry. Eur Heart J. 2026;47:2326–2341. doi: 10.1093/eurheartj/ehaf1074

5. Lv S, Wang Y, Zhang W, Shang H. The chemical components, action mechanisms, and clinical evidences of YiQiFuMai injection in the treatment of heart failure. Front Pharmacol. 2022;13:1040235. doi: 10.3389/fphar.2022.1040235

6. Wang X, Zhao Z, Mao J, Deng Y, Liu Z, Wang X, Zhao Y, Dai X, Wang Y, Yuan R, Zhong C, Fan H, Xie P, Du T, Zhang H, Wang X, Xu Y, Niu T, Tang Q, Wang G, Shang S, Zhao X, Yan X, Xia P, Liu C, Deng B, Wang L, Wu H, Dong B, Yu H, Zheng M, Wang Z, Zhao G, Li X, Mahemuti A, Li Z, Liu H, Yang J, Zhao M, Fan R, Tang E, Zhao G, Wang S, Zhou Z, Zhang J, Zhang B. Effect of Yiqi Fumai lyophilized injection on B-type natriuretic peptide levels in patients with acute decompensated ischemic heart failure: a multicenter, open-label, blinded-outcome, randomized controlled trial. Phytomedicine. 2026;155:158191. doi: 10.1016/j.phymed.2026.158191

7. Wang X, Zhao Z, Hou Y, Tang E, Zhao G, Wang S, Bi Y, Zhong C, Ren M, Zhang J, Mao J, Zhang B. Assessment of complementary treatment with Yiqi Fumai lyophilized injection on acute decompensated ischemic heart failure (ACT-ADIHF): rationale and design of a multicenter, randomized, controlled trial. Cardiovasc Drugs Ther. 2018;32:295–300. doi: 10.1007/s10557-018-6791-0

8. Angermann CE, Sehner S, Faller H, Güder G, Morbach C, Frantz S, Wegscheider K, Ertl G, Störk ST, INH Study Group and of the Competence Network Heart Failure. Longer-term effects of remote patient management following hospital discharge after acute systolic heart failure: the randomized E-INH trial. JACC Heart Fail. 2023;11:191– 206. doi: 10.1016/j.jchf.2022.10.016

9. Sapp JL, Sivakumaran S, Redpath CJ, Khan H, Parkash R, Exner DV, Healey JS, Thibault B, Sterns LD, Lam NHN, Manlucu J, Mokhtar A, Sumner G, McKinlay S, Kimber S, Mondesert B, Talajic M, Rouleau J, McCarron CE, Wells G, Tang ASL, RAFT Long-Term Study Team. Long-term outcomes of resynchronization-defibrillation for heart failure. N Engl J Med. 2024;390:212–220. doi: 10.1056/NEJMoa2304542

10. Howlett JG, Stebbins A, Petrie MC, Jhund PS, Castelvecchio S, Cherniavsky A, Sueta CA, Roy A, Piña IL, Wurm R, Drazner MH, Andersson B, Batlle C, Senni M, Chrzanowski L, Merkely B, Carson P, Desvigne-Nickens PM, Lee KL, Velazquez EJ, Al-Khalidi HR, STICH Trial Investigators. CABG improves outcomes in patients with ischemic cardiomyopathy: 10-year follow-up of the STICH trial. JACC Heart Fail. 2019;7:878–887. doi: 10.1016/j.jchf.2019.04.018

11. Hicks KA, Mahaffey KW, Mehran R, Nissen SE, Wiviott SD, Dunn B, Solomon SD, Marler JR, Teerlink JR, Farb A, Morrow DA, Targum SL, Sila CA, Hai MTT, Jaff MR, Joffe HV, Cutlip DE, Desai AS, Lewis EF, Gibson CM, Landray MJ, Lincoff AM, White CJ, Brooks SS, Rosenfield K, Domanski MJ, Lansky AJ, McMurray JJV, Tcheng JE, Steinhubl SR, Burton P, Mauri L, O’Connor CM, Pfeffer MA, Hung HMJ, Stockbridge NL, Chaitman BR, Temple RJ, Standardized Data Collection for Cardiovascular Trials Initiative (SCTI). 2017 cardiovascular and stroke endpoint definitions for clinical trials. J Am Coll Cardiol. 2018;71:1021–1034. doi: 10.1016/j.jacc.2017.12.048

12. Mebazaa A, Davison B, Chioncel O, Cohen-Solal A, Diaz R, Filippatos G, Metra M, Ponikowski P, Sliwa K, Voors AA, Edwards C, Novosadova M, Takagi K, Damasceno A, Saidu H, Gayat E, Pang PS, Celutkiene J, Cotter G. Safety, tolerability and efficacy of up-titration of guideline-directed medical therapies for acute heart failure (STRONG-HF): a multinational, open-label, randomised, trial. Lancet. 2022;400:1938–1952. doi: 10.1016/S0140-6736(22)02076-1

13. Voors AA, Angermann CE, Teerlink JR, Collins SP, Kosiborod M, Biegus J, Ferreira JP, Nassif ME, Psotka MA, Tromp J, Borleffs CJW, Ma C, Comin-Colet J, Fu M, Janssens SP, Kiss RG, Mentz RJ, Sakata Y, Schirmer H, Schou M, Schulze PC, Spinarova L, Volterrani M, Wranicz JK, Zeymer U, Zieroth S, Brueckmann M, Blatchford JP, Salsali A, Ponikowski P. The SGLT2 inhibitor empagliflozin in patients hospitalized for acute heart failure: a multinational randomized trial. Nat Med. 2022;28:568–574. doi: 10.1038/s41591-021-01659-1

14. Lee DS, Straus SE, Farkouh ME, Austin PC, Taljaard M, Chong A, Fahim C, Poon S, Cram P, Smith S, McKelvie RS, Porepa L, Hartleib M, Mitoff P, Iwanochko RM, MacDougall A, Shadowitz S, Abrams H, Elbarasi E, Fang J, Udell JA, Schull MJ, Mak S, Ross HJ, COACH Trial Investigators. Trial of an intervention to improve acute heart failure outcomes. N Engl J Med. 2023;388:22–32. doi: 10.1056/NEJMoa2211680

15. Wang H, Li Y, Chai K, Long Z, Yang Z, Du M, Wang S, Zhan S, Liu Y, Wan Y, Wang F, Yin P, Li W, Liao Y, Dong Y, Li X, Zhou J, Yiu KH, Zhou M, Huo Y, Yang J. Mortality in patients admitted to hospital with heart failure in China: a nationwide Cardiovascular Association Database-Heart Failure Centre Registry cohort study. Lancet Glob Health. 2024;12:e611–e622. doi: 10.1016/S2214-109X(23)00605-8

16. Harikrishnan S, Ganapathi S, Huffman MD, Agarwal A, Viswanathan S, Sreedharan M, Vijayaraghavan G, Bahuleyan CG, Biju R, Nair T, Pratapkumar N, Krishnakumar K, Rajalekshmi N, Suresh K, Sarma M, Safvan K, Rajamoni K, Jeemon P. Long-term prognosis in heart failure: findings from the ten-year follow-up of the Trivandrum registry. J Card Fail. Published online 2026. doi: 10.1016/j.cardfail.2026.07.028

17. Perera D, Ryan M, Morgan HP, Greenwood JP, Petrie MC, Dodd M, Weerackody R, O’Kane PD, Masci PG, Nazir MS, Papachristidis A, Chahal N, Khattar R, Ezad SM, Kapetanakis S, Dixon LJ, De Silva K, McDiarmid AK, Marber MS, McDonagh T, McCann GP, Clayton TC, Senior R, Chiribiri A, REVIVED-BCIS2 Investigators. Viability and outcomes with revascularization or medical therapy in ischemic ventricular dysfunction: a prespecified secondary analysis of the REVIVED-BCIS2 trial. JAMA Cardiol. 2023;8:1154–1161. doi: 10.1001/jamacardio.2023.3803

18. Wang N, Hibbert T, Ishak S, Raftopulos N, Abdo RM, Abhayaratna C, Rueter P, Vaduganathan M. Surrogate markers of clinical endpoints in clinical trials of heart failure. Eur J Heart Fail. 2026;28:172–182. doi: 10.1093/ejhf/xuag033

19. Mullens W, Dauw J, Martens P, Verbrugge FH, Nijst P, Meekers E, Tartaglia K, Chenot F, Moubayed S, Dierckx R, Blouard P, Troisfontaines P, Derthoo D, Smolders W, Bruckers L, Droogne W, ter Maaten JM, Damman K, Lassus J, Mebazaa A, Filippatos G, Ruschitzka F, Dupont M, ADVOR Study Group. Acetazolamide in acute decompensated heart failure with volume overload. N Engl J Med. 2022;387:1185– 1195. doi: 10.1056/NEJMoa2203094

20. Vrints C, Andreotti F, Koskinas KC, Rossello X, Adamo M, Ainslie J, Banning AP, Budaj A, Buechel RR, Chiariello GA, Chieffo A, Christodorescu RM, Deaton C, Doenst T, Jones HW, Kunadian V, Mehilli J, Milojevic M, Piek JJ, Pugliese F, Rubboli A, Semb AG, Senior R, Ten Berg JM, Van Belle E, Van Craenenbroeck EM, Vidal-Perez R, Winther S, ESC Scientific Document Group. 2024 ESC guidelines for the management of chronic coronary syndromes. Eur Heart J. 2024;45:3415–3537. doi: 10.1093/eurheartj/ehae177

21. Gawaz M, Geisler T, Borst O. Current concepts and novel targets for antiplatelet therapy. Nat Rev Cardiol. 2023;20:583–599. doi: 10.1038/s41569-023-00854-6

22. Schulte C, Pieper L, Frye M, Waldeyer C, Neumann JT, Brunner FJ, Pula G. Antiplatelet drugs do not protect from platelet-leukocyte aggregation in coronary artery disease. J Thromb Haemost. 2024;22:553–557. doi: 10.1016/j.jtha.2023.04.041

23. Han X, Zhang Y, Qiao O, Ji H, Zhang X, Wang W, Li X, Wang J, Li D, Ju A, Liu C, Gao W. Proteomic analysis reveals the protective effects of Yiqi Fumai lyophilized injection on chronic heart failure by improving myocardial energy metabolism. Front Pharmacol. 2021;12:719532. doi: 10.3389/fphar.2021.719532

24. Huang X, Zhang T, Gao X, Huan X, Li Y. Novel antiplatelet activity of ginsenoside Re through the inhibition of high shear stress-induced platelet aggregation. J Cardiovasc Pharmacol. 2023;82:40–51. doi: 10.1097/FJC.0000000000001417

25. Wang Y, Liu L, Li J, You Y, Xiao S, Feng J, Yin X, Liao F, You Y. Involvement of Piezo 1 in inhibition of shear-induced platelet activation and arterial thrombosis by ginsenoside Rb1. Br J Pharmacol. 2025;182:1957–1974. doi: 10.1111/bph.17434

26. Nie Y, Zhang Y, Li Z, Wan M, Li D. Injection of YiQiFuMai powder protects against heart failure via inhibiting p38 and ERK1/2 MAPKs activation. Pharm Biol. 2022;60:570– 578. doi: 10.1080/13880209.2022.2038207

27. Dai S, Huang Z, Liu J, Wu L, Zhao Q, Gong S, Zhang Y, Yu B, Li F, Kou J. Angeloylgomisin O from YiQiFuMai lyophilized injection attenuates heart failure by inhibiting endothelial-mesenchymal transition via ACE2. Chin J Nat Med. 2026;24:1486–1498. doi: 10.1016/S1875-5364(26)61235-6

28. Fan L, Jia Y, Li Y, Yang Z, Zuo Y, Zhang H, Liu X, Lv S. Targeting the Nrf2-SLC7A11/GPX4 pathway to inhibit ferroptosis: mechanism of Yiqi Fumai formula in acute decompensated heart failure. QJM. Published online 2026. doi: 10.1093/qjmed/hcag220

29. Zheng D, Bai J, Wang Y, Li X, Chu Y, Li D, Ju A, Xie Y, Li W. Herb-drug interaction study of Yiqi Fumai lyophilized injection (YQFM) on pharmacokinetics of aspirin, nifedipine, and clopidogrel in rats. Biomed Chromatogr. 2024;38:e6018. doi: 10.1002/bmc.6018

30. Schandelmaier S, Briel M, Varadhan R, Schmid CH, Devasenapathy N, Hayward RA, Gagnier J, Borenstein M, van der Heijden GJMG, Dahabreh IJ, Sun X, Sauerbrei W, Walsh M, Ioannidis JPA, Thabane L, Guyatt GH. Development of the Instrument to assess the Credibility of Effect Modification Analyses (ICEMAN) in randomized controlled trials and meta-analyses. CMAJ. 2020;192:E901–E906. doi: 10.1503/cmaj.200077

